# Scale-Dependent Convergence of Individualized Functional Connectivity Deviations in Major Depressive Disorder

**DOI:** 10.64898/2026.12.02.26369269

**Authors:** Xueqin Wang, Ruoyun Zhang, Yan Sun, Zhiliang Long, the DIRECT Consortium, Debo Dong, Yulin Wang

**Affiliations:** Key Laboratory of Cognition and Personality, Ministry of Education, Faculty of Psychology, Southwest University, Chongqing, China; Institute of Neuroscience and Medicine, Brain & Behaviour (INM-7), Research Centre Jülich, Jülich, Germany; Sleep and NeuroImaging Center, Faculty of Psychology, Southwest University, Chongqing, China

**Author notes:** These authors contributed equally to this work (Xueqin Wang, Ruoyun Zhang). **Correspondence to:** Debo Dong, Key Laboratory of Cognition and Personality, Faculty of Psychology, Southwest University, Chongqing 400715, China; Yulin Wang, Key Laboratory of Cognition and Personality, Faculty of Psychology, Southwest University, Chongqing 400715, China.

**Keywords:** Major depressive disorder, normative modeling, functional connectivity, neurobiological heterogeneity, multiscale organization

## Abstract

**BACKGROUND:** Functional connectivity (FC) abnormalities in major depressive disorder (MDD) repeatedly involve common brain systems, yet the connections affected vary markedly between patients. Whether these individual differences follow a common organization at broader spatial scales remains unclear.

**METHODS:** We used normative modeling to characterize positive and negative resting-state FC deviations in a multisite cohort of 2,880 participants, including 1,577 individuals with MDD and 1,303 healthy controls. Individual deviations were examined at the levels of connections, brain regions, and large-scale functional networks.

**RESULTS:** Individuals with MDD showed a greater burden of extreme positive and negative deviations, although the same abnormal connection was rarely shared across patients (maximum overlap, 3.68%). At the regional and network levels, deviations showed greater overlap in MDD, involving association, medial temporal, thalamic, and striatal systems. Positive deviations were distributed more broadly, whereas negative deviations showed a more restricted pattern. The regional and network patterns remained similar across the reported sensitivity analyses.

**CONCLUSIONS:** Highly individualized FC deviations in MDD can involve recurring brain systems when examined at broader spatial scales. These findings help reconcile connection-level heterogeneity with the repeated involvement of common regions and functional networks in depression.

## INTRODUCTION

Major depressive disorder (MDD) is characterized by substantial variation in symptoms, illness course, and treatment response (1,2). Brain imaging studies have nevertheless linked depression to recurring alterations in distributed functional systems (3), including networks involved in internally oriented cognition, cognitive control, and affective processing (4,5). Yet studies often disagree about which functional connections (FCs) are affected and whether their strength is higher or lower in patients (3,6). Moreover, even reliable group-level effects may not accurately represent the abnormalities present in individual patients (7,8). These observations raise a question that cannot be resolved by group averages alone. How can individual FC abnormalities vary so extensively when many studies implicate similar brain systems?

Normative modeling provides a means of examining this question at the individual level. Rather than comparing only group averages, it estimates an expected range of brain measures and quantifies each person’s deviations from that range (9,10). Applied to MDD, this approach has demonstrated considerable variation in the number and spatial distribution of FC deviations (3,6). Studies examining whole-brain functional connectomes (11), dynamic connectivity (12), multilevel connectivity representations (13), and network topology (14) have described heterogeneous patterns. Other work has used individual deviation profiles to identify functional subtypes (15), some of which differ in their responses to treatment (16). These findings demonstrate the value of characterizing individual abnormalities. They provide less insight, however, into whether different individual profiles involve a recurring set of brain systems.

The spatial organization of individualized abnormalities is not equivalent to the classification of patients into subtypes (3). Extreme deviations may occur at different locations across patients, even within the same diagnosis (6,17). However, a connection is embedded within a larger functional organization. Different affected connections can involve the same brain regions or systems without sharing identical endpoints (18). Because functional brain organization spans multiple spatial scales (19), little overlap at the level of individual connections need not imply an absence of common patterns at regional or network levels. Determining whether this form of convergence occurs in MDD could clarify how individualized connectome abnormalities relate to recurring group-level observations.

Here, we examined the spatial organization of individual FC deviations in a large multisite MDD cohort using normative modeling (Fig. 1). We addressed two related questions. First, how extensively do patients differ in the burden and location of extreme deviations at individual connections? Second, do these deviations involve recurring brain regions and large-scale functional networks, and does their organization differ for positive and negative deviations? We examined the consistency of the regional and network patterns across alternative thresholds and available demographic and clinical subgroups. Our aim was to characterize where individual variation and shared organization coexist, rather than to infer a common causal mechanism or clinical subtype.

**Figure 1.**
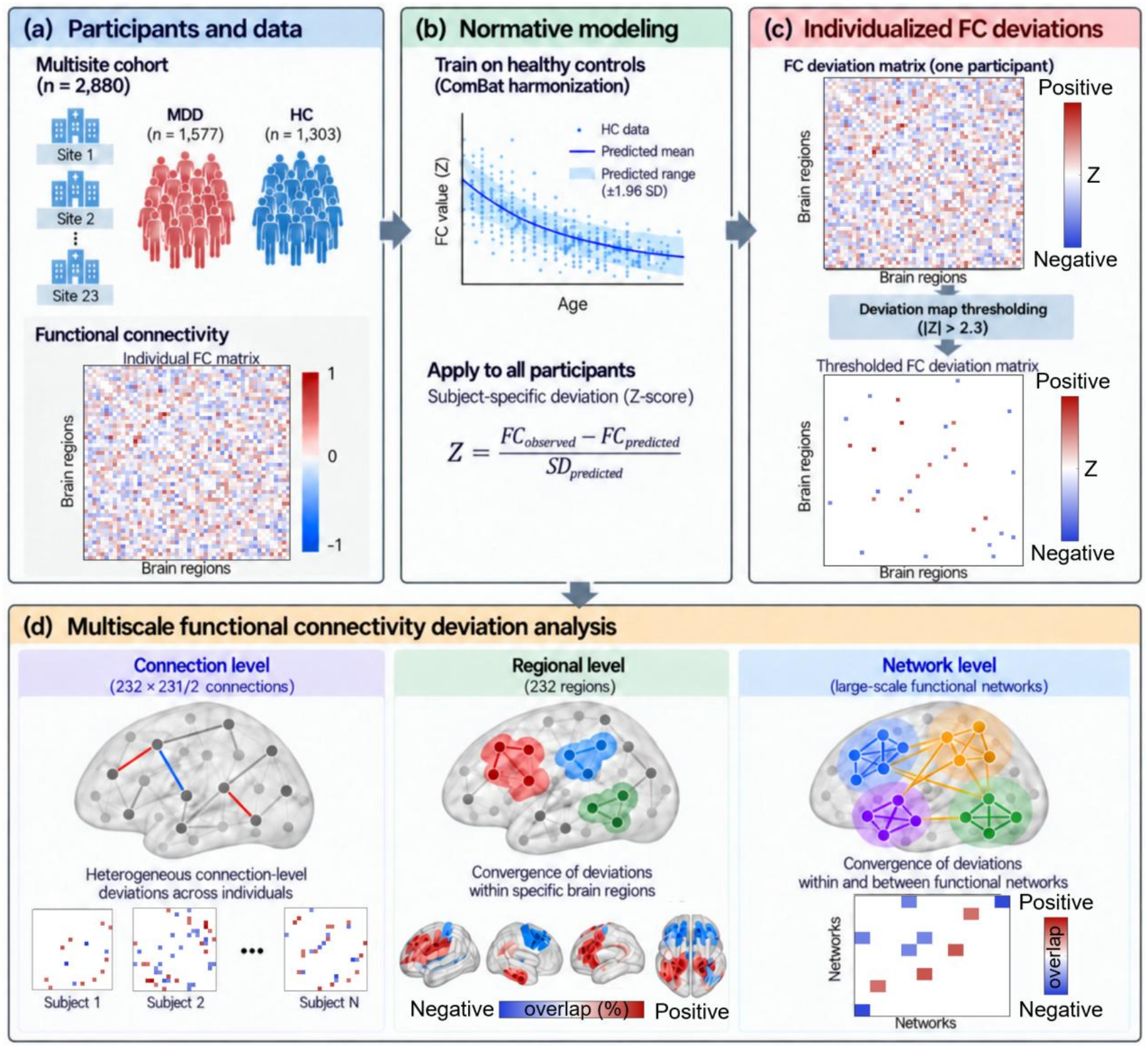
Study overview for multiscale framework for characterizing individualized functional connectivity deviations in MDD. **(a)** Participants and functional connectivity. Resting-state fMRI data from a multisite cohort of 2,880 participants, including 1,577 individuals with major depressive disorder (MDD) and 1,303 healthy controls (HC) across 23 sites, were used to construct individual whole-brain functional connectivity (FC) matrices based on 232 cortical and subcortical regions. **(b)** Normative modeling. After intersite harmonization, normative models were trained in healthy controls to estimate the expected FC value for each connection as a function of relevant covariates. Subject-specific deviation scores were then calculated as standardized differences between observed and model-predicted FC values. **(c)** Individualized FC deviation mapping. For each participant, connection-wise deviation scores were assembled into a symmetric FC deviation matrix. Extreme positive and negative deviations were identified using (|*Z*|>2.3), yielding an individualized thresholded deviation map. **(d)** Multiscale organization of FC deviations. Individualized deviations were characterized at three spatial scales. The connection level comprised 26,796 pairwise connections. At the regional level, extreme connections were assigned to the 232 brain regions they involved. At the network level, deviations were summarized within and between large-scale functional systems. This framework was used to test whether highly individualized connection-level abnormalities converge onto shared regional and network-level organization in MDD.

## METHODS

### Participants

This study used data from the Depression Imaging REsearch ConsorTium (DIRECT) (20,21), a large-scale multicenter dataset comprising 1,660 individuals with MDD and 1,341 healthy controls. All participants underwent structural and resting-state functional MRI. Detailed descriptions of participating sites and MRI acquisition protocols have been reported previously (20,21). Depressive symptoms in patients were assessed by trained clinicians using the Hamilton Depression Rating Scale (HAMD). After quality control (see below), the final sample comprised 2,880 participants, including 1,577 individuals with MDD and 1,303 healthy controls. Demographic characteristics, including age, sex, site, and education, together with clinical variables including episode status (first episode or recurrent), medication exposure, and symptom severity, are summarized in Table 1. Site distribution by diagnostic group is reported in Table S1. The present study involved secondary analysis of de-identified data from the DIRECT Phase II data-sharing initiative. The original protocols were approved by the local ethics review committees of all participating sites, and all participants provided written informed consent before data sharing.

**Table 1.** Demographic and Clinical Characteristics of the Analyzed Dataset.

| Variable | MDD (*n*=1577) | HC (*n*=1303) | Statistic |
|---|---|---|---|
| Age, years, mean (SD) | 32.81 (13.11) | 32.25 (12.91) | Welch *t*(2791.29)=1.16, *p*=0.247 |
| Sex, *n* (%) | Male: 571 (36.2%), Female: 1006 (63.8%) | Male: 557 (42.7%), Female: 746 (57.3%) | χ<sup>2</sup>(1)=12.53, *p*=4.00e-04 |
| Education, years, mean (SD) | 12.05 (3.72) | 13.68 (3.58) | Welch *t*(2802.41)=-11.87, *p*=1.02e-31 |
| First episode, *n* (%) | Yes: 987 (69.4%), No: 435 (30.6%) |  | Valid *n*=1422, missing/other=155 |
| On medication, *n* (%) | Yes: 659 (52.2%), No: 603 (47.8%) |  | Valid *n*=1262, missing=315 |
| HAMDTotal, mean (SD) | 22.55 (8.11) |  | Valid *n*=1328, missing=249 |
| HAMATotal, mean (SD) | 18.32 (8.63) |  | Valid *n*=803, missing=774 |

### Imaging Quality Control

Neuroimaging data were quality controlled for head motion, spatial normalization accuracy, and brain coverage. Participants were excluded if resting-state fMRI scans showed excessive motion, defined as mean frame-wise displacement (FD) > 0.3 mm or more than 20% of volumes with FD > 0.5 mm (22), poor spatial registration, or incomplete brain coverage. Scans were required to provide adequate coverage of both cortical and subcortical regions. Participants lacking complete age, sex, or site information were also excluded to meet the requirements of subsequent analyses. Following quality control, 2,880 participants remained, including 1,577 individuals with MDD and 1,303 healthy controls.

### MRI Data Preprocessing

Neuroimaging preprocessing followed the DIRECT data-sharing framework and standardized DPABISurf pipeline (20,23). For resting-state functional images, the first ten volumes were removed to allow for magnetization equilibrium and signal stabilization. Subsequent preprocessing was performed using fMRIPrep (24) and included motion correction, slice-timing correction, brain tissue segmentation, and cortical surface reconstruction. Functional images were registered to the corresponding structural images, and BOLD time series were normalized to the MNI152NLin2009cAsym standard space. Further denoising and temporal preprocessing included regression of cerebrospinal fluid and white matter signals, removal of head-motion effects using the Friston 24-parameter model, and band-pass filtering at 0.01-0.1 Hz. Finally, the preprocessed data were spatially smoothed using a 6-mm full-width-at-half-maximum Gaussian kernel.

### Functional Connectivity Construction

Functional connectivity was characterized using the Schaefer cortical atlas, comprising 200 cortical parcels (25), and the Tian subcortical atlas, comprising 32 subcortical regions (26). Cerebellar regions were excluded because complete cerebellar acquisition was not consistently available across participating sites. Cortical parcels were assigned to the seven canonical functional networks defined by Yeo et al.(27), whereas subcortical regions were grouped into thalamic, striatal, and medial temporal lobe categories. For each participant, the mean BOLD time series was extracted from each region of interest and pairwise Pearson correlations were calculated to construct an individual FC matrix. Gaussian-gamma mixture modeling was then applied within each FC matrix to improve discrimination of reliable connectivity patterns from background variability. By modeling the distinct statistical distributions of signal and noise components, this procedure reduces the influence of connectivity values likely attributable to noise (28–30). Details of this normalization procedure are given in the Supplementary Materials. ComBat harmonization was subsequently applied to account for intersite variability.

### Normative Modeling

Normative models were established using Gaussian process regression implemented in the Predictive Clinical Neuroscience Toolkit (10) to estimate the expected FC value for each pairwise connection. Age, sex, and mean FD were included as covariates. Individual deviations from the normative range were quantified for each connection using *z* scores, defined as the difference between the observed and model-predicted FC values relative to the estimated predictive variance. For individuals with MDD, normative models were fitted in healthy controls and then applied to patients to derive individualized deviation scores. For healthy controls, deviation estimates were generated using tenfold cross-validation, such that each participant was evaluated using a model trained on the remaining nine folds and was therefore excluded from model fitting. This procedure was repeated until deviation profiles were obtained for all controls. Model performance was evaluated using established validation metrics reported in the Supplementary Materials (Figure S1). The primary measures of interest were subject-specific FC deviation profiles, represented as *z* scores, examined at the levels of individual connections, brain regions, and canonical functional networks.

### Multiscale Analysis of FC Deviations

To characterize atypical FC at the individual level, we applied thresholds to normative z scores. Connections with |Z| > 2.3 were classified as extreme deviations. Previous normative modeling studies have used alternative criteria, including |Z| > 1.96 (31) and |Z| > 2.6 (11,32). We selected |Z| > 2.3 to identify heterogeneous individual abnormalities while limiting less extreme departures from the normative range (29). The main analyses were repeated using |Z| > 1.96 and |Z| > 2.6 to assess the sensitivity of the findings to threshold selection.

At the connection level, we quantified the number of extreme positive and negative deviations for each participant and compared deviation burden between groups using Wilcoxon rank-sum tests. Group differences in the relative proportion of positive versus negative FC deviations were evaluated using independent two-sample *t* tests. Interindividual convergence was quantified, for each connection, as the proportion of participants showing an extreme deviation. Group differences in connection-level overlap were assessed using 10,000 permutations of diagnostic labels followed by Benjamini-Hochberg false discovery rate (FDR) correction.

At the regional level, extreme connection-level deviations were aggregated according to their corresponding brain regions. For each participant, regional deviation degree was defined as the number of extreme connections involving a given region, reflecting the extent to which abnormal connections converged on that region. Because regional deviation degree can vary substantially across individuals, regional convergence was examined across deviation-degree thresholds (τ = 1–15), rather than at a single cutoff. The upper limit of τ = 15 was determined empirically because values above this threshold occurred in only 3.7% of participants. At each threshold, we calculated the proportion of participants whose regional deviation degree reached or exceeded that value. The resulting curves were summarized by the area under the curve (AUC), which captures regional convergence across the specified threshold range. Group differences in regional AUC were assessed using 10,000 permutation tests with FDR correction.

At the network level, connection-level deviations were further summarized according to canonical functional network assignments. For each participant, we calculated the proportion of extreme deviations occurring within and between each pair of networks. Network-level convergence was examined across overlap thresholds ranging from 1% to 10%. Thresholds above 10% were not considered because network-level overlap beyond this value was observed in only approximately 3.5% of participants. Group differences were assessed using 10,000 label permutations followed by Benjamini-Hochberg FDR correction.

### Sensitivity Analyses

To evaluate robustness, we examined whether the primary findings were sensitive to alternative thresholds or key demographic and clinical factors, including sex, episode status, medication exposure, and acquisition site. The main analyses were repeated using alternative thresholds for extreme deviations (|*Z*| > 1.96 and |*Z*| > 2.6) and alternative regional threshold ranges (τ = 1-10 and τ = 1-20). Analyses were also repeated separately in male and female participants, in first-episode MDD participants, and after excluding participants receiving psychotropic medication. Because regional and network convergence represented the primary findings, robustness at these two levels was quantified by correlating each sensitivity-derived MDD-HC difference pattern with the corresponding pattern from the primary analysis.

## RESULTS

### Connection-level FC Deviations Show Pronounced Interindividual Heterogeneity

We first asked whether MDD was associated with a greater overall burden of extreme FC deviations. Substantial interindividual variability was evident in both groups. Among individuals with MDD, positive deviations ranged from 29 to 2,179 connections (median = 333), whereas negative deviations ranged from 35 to 1,674 connections (median = 286). In healthy controls, positive deviations ranged from 37 to 1,168 (median = 293), and negative deviations ranged from 15 to 1,189 (median = 267). Compared with healthy controls, individuals with MDD showed a greater burden of both positive and negative extreme deviations (Fig. 2). Wilcoxon rank-sum tests confirmed these differences for positive deviations (*z* = 6.06, *P* = 1.36 × 10⁻⁹) and negative deviations (*z* = 4.30, *P* = 1.71 × 10⁻⁵). The positive-to-negative deviation ratio also differed between groups (two-sample *t* test, *t* = 2.03, *P* = 0.04). Thus, MDD was characterized by deviations in both directions rather than a uniform shift toward either increased or decreased FC.

**Figure 2.**
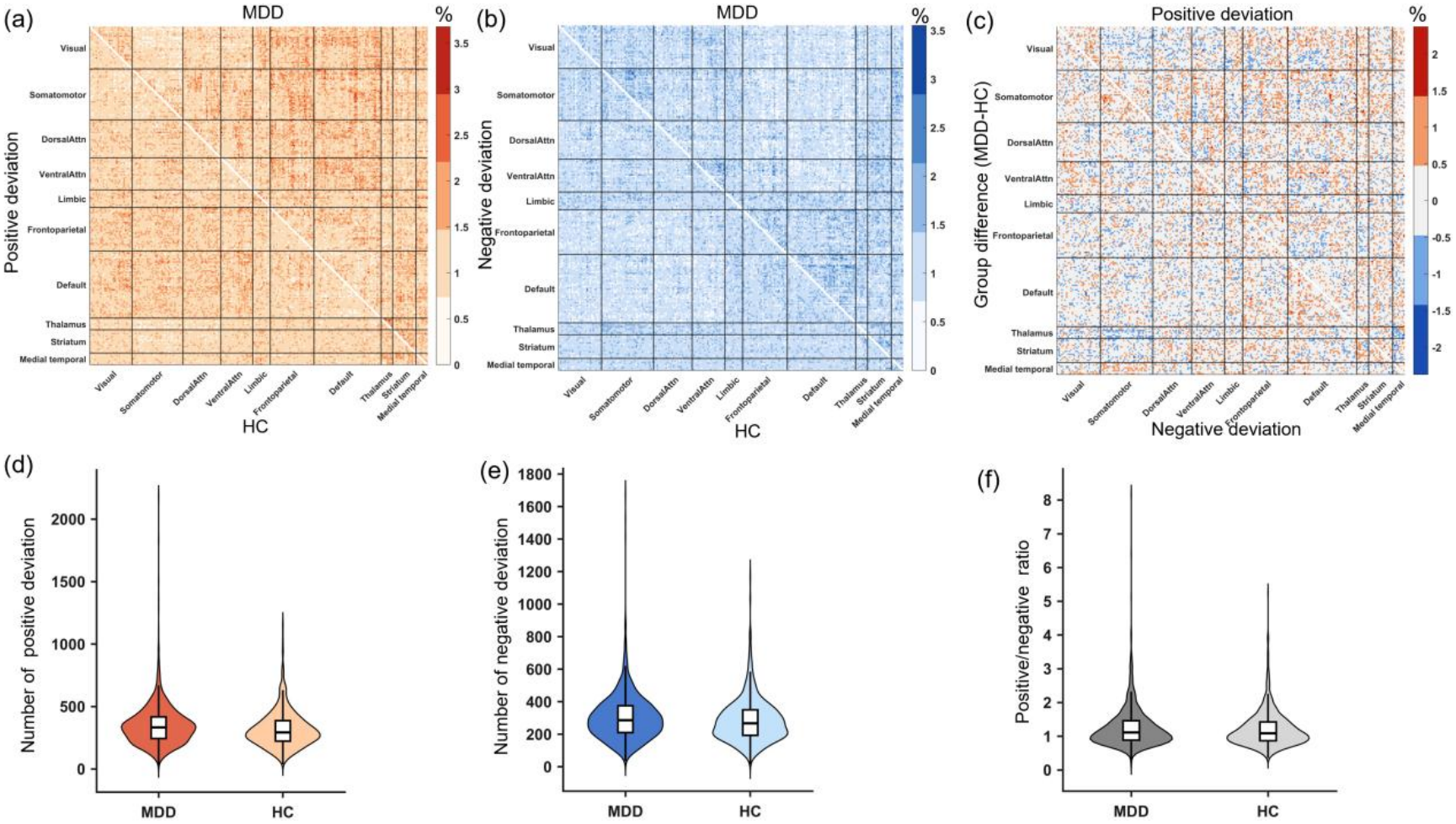
Connection-level heterogeneity and group differences in FC deviation overlap. **a-b**, Heat maps showing the proportion of participants sharing the same FC deviation at each connection. Positive deviations are shown in orange and represent FC values above those predicted by the normative model. Negative deviations are shown in blue and represent FC values below the model-derived expectation. The upper and lower triangles show deviation overlap in MDD and healthy control participants, respectively. **c**, Unthresholded MDD-HC differences in connection-level overlap. The upper triangle shows group differences for positive deviations and the lower triangle shows group differences for negative deviations. **d**, Distribution of the number of positive extreme deviations. **e**, Distribution of the number of negative extreme deviations. **f**, Distribution of the positive-to-negative deviation ratio.

We next asked whether this greater deviation burden involved the same connections across individuals. For each connection, we calculated the proportion of participants showing an extreme deviation separately in the MDD and healthy control groups (Fig. 2). Connection-level overlap was generally low, with maximal overlap of 3.68% in MDD and 2.76% in healthy controls, consistent with pronounced interindividual heterogeneity. Nevertheless, permutation-based inference with 10,000 group-label permutations and Benjamini-Hochberg FDR correction identified a small number of connections with significantly different overlap between groups: 8 connections for positive deviations and 4 connections for negative deviations (*P*_FDR < 0.05). These results indicate that FC abnormalities in MDD are predominantly individualized at the level of specific connections, although a limited subset of connections shows shared disease-related deviations.

### Heterogeneous FC Deviations Converge on Common Regional Systems

Given the limited overlap at individual connections, we next examined whether the deviations involved recurring brain regions. Regional deviation degree was defined as the number of extreme connections (|Z| > 2.3) involving each region. To avoid relying on one degree threshold, we summarized the overlap curves across τ = 1–15 using AUC. Group differences were assessed with permutation testing and FDR correction.

For positive deviations, regional overlap in individuals with MDD ranged from 61.3%-78.5% at the lowest threshold (τ = 1) and from 0.82%-4.5% at the highest threshold (τ = 15) (Fig. 3a). For negative deviations, regional overlap ranged from 54.7%-73.9% at τ = 1 and from 0.44%-3.6% at τ = 15 (Fig. 3b). Relative to healthy controls, MDD showed significantly greater regional convergence in multiple brain regions. Positive deviations displayed the broader pattern, involving default mode regions including the bilateral precuneus, posterior and middle cingulate cortices, and medial frontal cortex. Temporal association regions included the bilateral superior and middle temporal gyri, angular gyri, and temporal poles. Frontoparietal control regions included the middle and superior frontal gyri and inferior frontal regions (Fig. 3c). Additional convergence involved the hippocampus, parahippocampal gyrus, amygdala, thalamus, and striatum. Negative deviation convergence was more restricted and was primarily observed in frontoparietal and temporoparietal association systems, including bilateral inferior frontal triangular and opercular regions, inferior parietal and supramarginal regions, angular gyrus, and superior temporal cortex, with additional involvement of the precentral region and rolandic operculum (Fig. 3d). No region showed greater convergence in healthy controls than in MDD. Regional convergence remained consistent when alternative threshold ranges (τ = 1-10 and τ = 1-20) were used.

**Figure 3.**
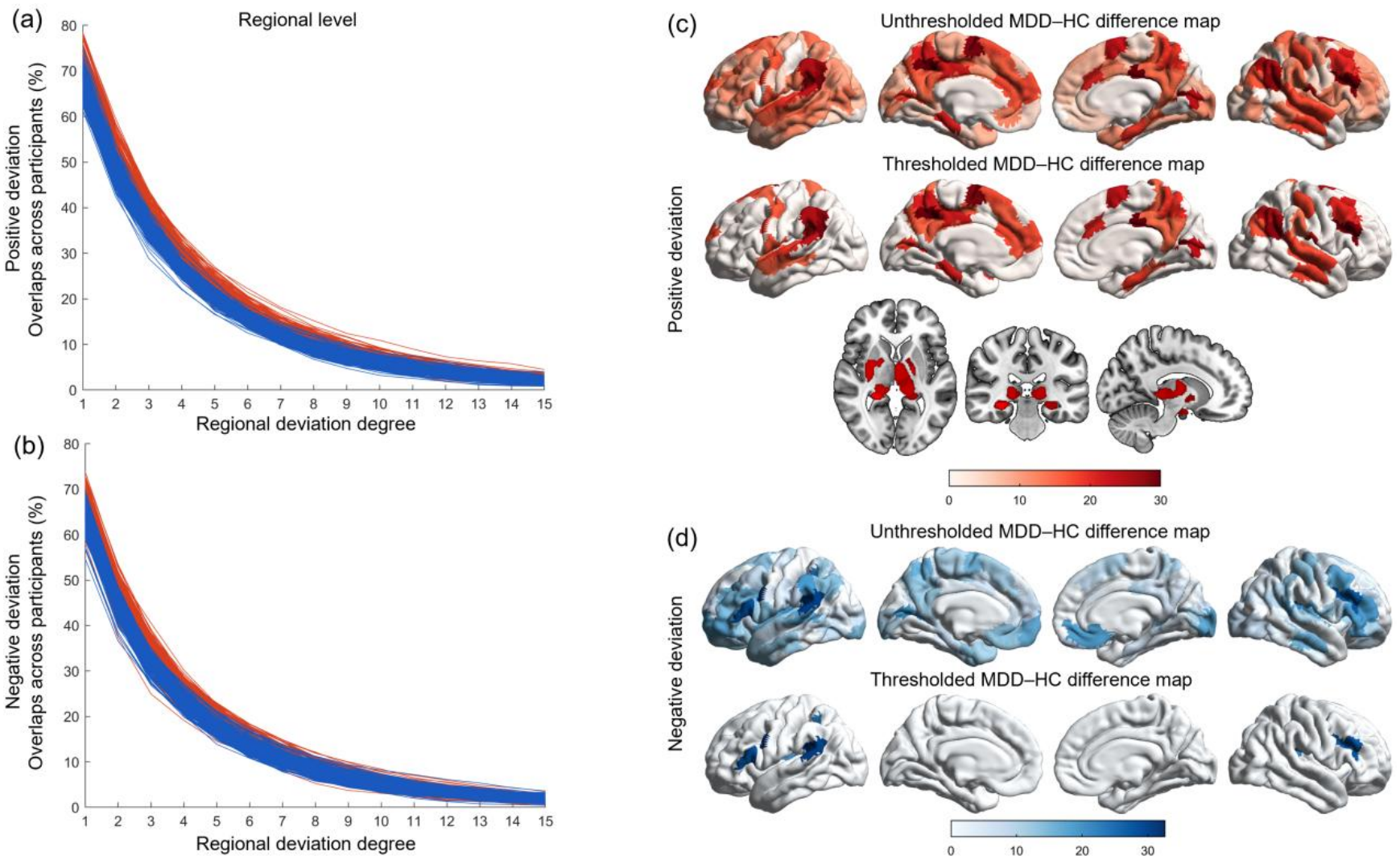
Regional convergence and between-group differences in FC deviation overlap. **a-b**, Line plots showing participant-level convergence at the regional scale. The proportion of participants exhibiting positive (a) or negative (b) regional deviation degrees is shown across 15 thresholds, with individual lines representing brain regions. Red and blue denote MDD and healthy control groups, respectively. **c-d**, Regional MDD-HC differences in deviation overlap, shown separately for positive (c) and negative (d) deviations. Relative differences were calculated as the percentage difference in overlap between groups normalized by the overlap observed in the healthy control group.

### FC Deviations Converge at the Level of Large-scale Functional Networks

We next examined whether recurring regional involvement was accompanied by overlap at the level of large-scale functional networks. Extreme connections were assigned to within- and between-network categories. Network convergence was evaluated across overlap thresholds from 1% to 10%, and group differences were assessed using permutation testing with FDR correction.

At the network level, positive deviation overlap ranged from 15.12%-54.41% at the lowest threshold (τ = 1) and from 0%-6.28% at the highest threshold (Fig. 4a). Negative deviation overlap ranged from 13.74%-48.70% at τ = 1 and from 0%-5.0% at the highest threshold (Fig. 4b). Positive deviations showed a broad convergence pattern across multiple systems, including dorsal-ventral attention coupling and interactions of attention networks with frontoparietal, default mode, somatomotor, and limbic networks. Positive convergence also involved cortico-subcortical interactions with the thalamus, striatum, and medial temporal regions (Fig. 4c). In contrast, negative deviations showed a more selective network pattern, involving within-network deviations in the default mode and frontoparietal systems, interactions between attention-related and sensory systems, and specific cortico-subcortical pathways linking the thalamus, striatum, and medial temporal regions with cortical networks (Fig. 4d). Thus, increased and decreased FC deviations converged into distinct but complementary large-scale network configurations in MDD.

**Figure 4.**
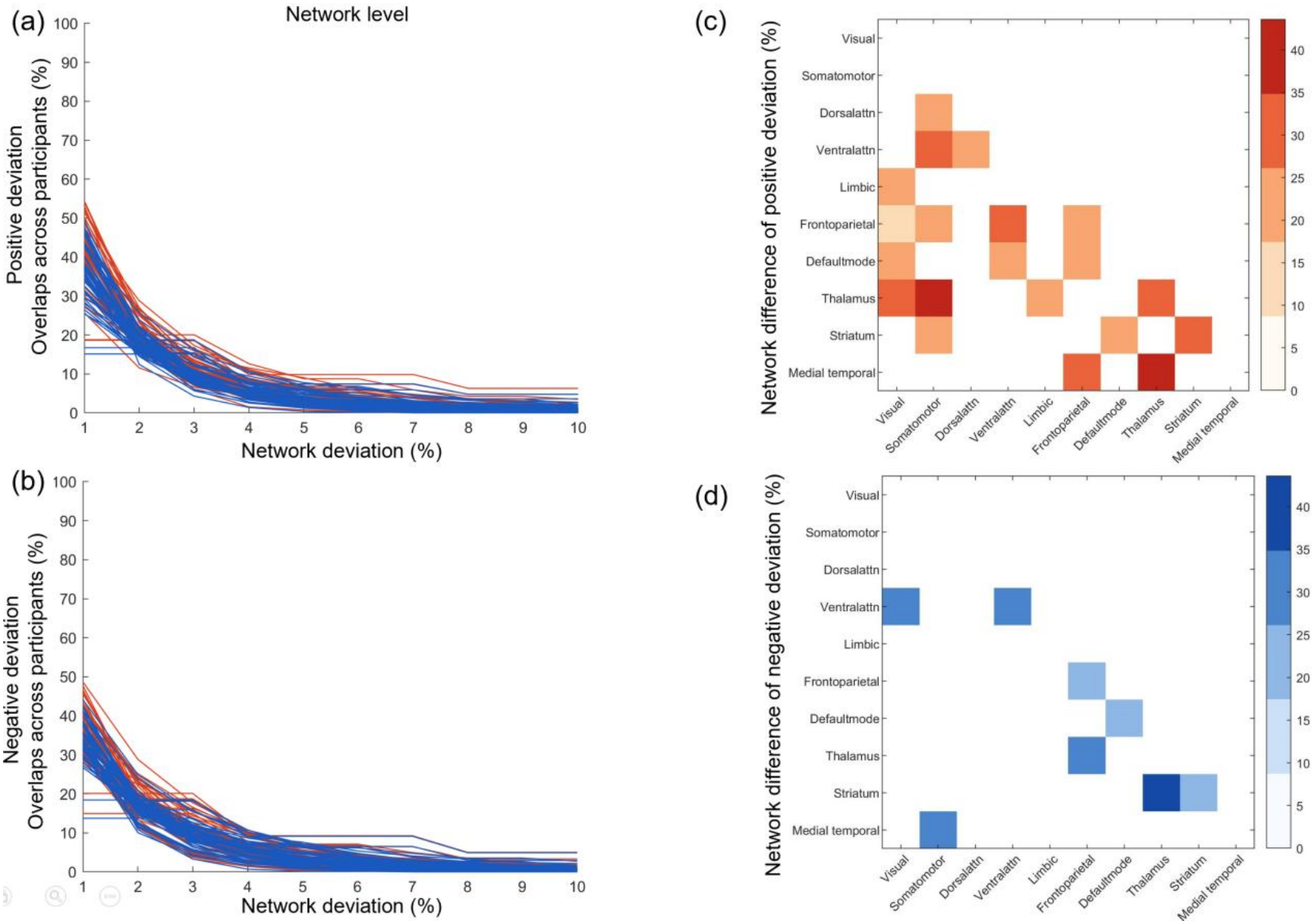
Network convergence and between-group differences in FC deviation overlap. **a-b**, Line plots showing participant-level convergence at the network scale. The percentage overlap of positive (a) and negative (b) network deviations is shown across participants, with each line representing a within- or between-network connection. Orange and blue denote MDD and healthy control groups, respectively. **c-d**, Network-level MDD-HC differences in deviation overlap, shown separately for positive (c) and negative (d) deviations. Each matrix summarizes relative differences in overlap for within- and between-network connections, expressed as the percentage difference relative to the healthy control group.

### Sensitivity Analyses

Sensitivity analyses supported the robustness of the primary findings. Using alternative thresholds to define extreme deviations (|*Z*| > 1.96 and |*Z*| > 2.6), alternative regional threshold ranges (τ = 1-10 and τ = 1-20), and analyses examining sex, episode status, and medication exposure yielded MDD-HC difference patterns that were strongly consistent with the primary regional and network results (Supplementary Table S2). Correlations with the primary patterns ranged from 0.71 to 0.99 at the regional level and from 0.82 to 0.95 at the network level, indicating that the observed convergence was robust to threshold selection and key demographic and clinical factors. Additionally, we examined potential residual effects of head motion by testing the association between mean FD and connection-wise deviation scores (*Z*-scores) separately in the MDD and HC groups. No association remained significant after correction for multiple comparisons, including in partial correlation analyses controlling for age and sex. These findings suggest that residual head motion was unlikely to systematically influence the estimated FC deviation scores.

## DISCUSSION

Neuroimaging studies of MDD have long faced an apparent discrepancy. Individual patients differ markedly in their functional connectivity (FC) abnormalities, whereas group studies repeatedly implicate a smaller set of brain systems (7,33). By examining normative FC deviations across three spatial scales, we found that these observations can coexist. Individuals with MDD showed more extreme deviations than healthy controls, but very few specific connections were abnormal in the same direction across many patients. At the regional and network levels, deviations were more extensively shared, particularly across association and cortico-subcortical systems. Positive and negative deviations differed in their spatial distributions. These findings suggest that commonality in MDD-related FC abnormalities may be more readily detected in the systems involved than in the precise connections affected (10,18).

The limited overlap of abnormal connections accords with previous normative modeling studies showing pronounced individual variability in depression (3,6). Such variability may also help explain why conventional case-control studies have reported inconsistent FC alterations. When abnormalities differ across individuals in location or direction, their effects may be attenuated by averaging (17). Notably, patients in our study had a greater overall burden of both positive and negative extreme deviations, despite sharing few specific abnormal connections. The number of atypical connections and the degree of overlap across individuals therefore capture different aspects of FC heterogeneity. More extreme connections in a patient do not necessarily establish impaired network integrity, just as low overlap at individual connections does not rule out recurring abnormalities involving broader brain systems (18).

The regional findings help explain how this broader commonality can arise. Connections that differed across patients nonetheless involved a recurring set of regions, consistent with the proposal that estimates of neurobiological heterogeneity depend partly on the scale of analysis (34). This observation also fits accounts of psychiatric brain abnormalities that emphasize distributed systems rather than a single focal lesion (35,36). Positive deviations showed relatively broad regional involvement, including medial frontal, cingulate, precuneus, and temporal association cortex, together with medial temporal, thalamic, and striatal structures. These regions participate in self-referential processing (37,38), emotion regulation (39), reward-related functions (40), and the integration of affective and contextual information (41–43). Negative deviations showed a more restricted distribution involving frontoparietal and temporoparietal association cortex. These regions have been implicated in cognitive control (44), attentional selection (45), and perceptual integration (46), functions that are often altered in depression (47–49). The results therefore identify recurring anatomical systems implicated by individual deviations. They do not establish that the affected regions account for particular symptoms or that all patients share the same functional impairment.

At the network level, the contrast between the two directions of deviation became more apparent. Earlier studies have described considerable variability in the network abnormalities observed in MDD (11). Here, positive deviations involved a relatively broad pattern of overlap across attention, default mode, frontoparietal, somatomotor, and limbic systems, as well as connections to the thalamus, striatum, and medial temporal regions. These networks support internally oriented cognition and the control of attention (37,45). The cortico-subcortical involvement is also consistent with studies emphasizing frontostriatal alterations in depression and related reward circuitry across psychiatric conditions (50,51). Negative deviations were more selective, involving connections within default mode and frontoparietal networks and particular attention–sensory and cortico-subcortical interactions. These patterns are relevant to work that conceptualizes depression in terms of distributed brain circuits (55,56). Importantly, deviations above or below normative expectations should not be equated with increased or decreased neural activity. The present findings describe where deviations in the two directions recur, not how information processing is altered in these circuits.

Previous normative modeling studies of MDD have primarily used deviation profiles to describe individual variability or distinguish patient subgroups (11,12,33). Our study addresses a complementary aspect of heterogeneity by asking whether different profiles are organized around recurring regions and networks. Similar questions have been examined in other psychiatric conditions, including recent multiscale analyses of autism (29). The present study extends this line of inquiry to MDD, while earlier work cautions that group-level connectivity differences should not be equated with the deviations found in individual patients (8,11,18,57). Connection-level profiles may be useful for characterizing individual differences, whereas regional and network summaries may reveal systems repeatedly implicated across patients. Whether these levels capture different symptom dimensions, illness trajectories, or treatment responses remains unknown. Linking the multiscale deviation measures to these clinical outcomes is an important next step, particularly in light of efforts to identify clinically informative subtypes of depression (33).

The strengths of the present study include its large multisite sample, individualized normative modeling of the functional connectome, and systematic examination of FC deviations across spatial scales. The regional and network patterns were also similar across the reported threshold and subgroup analyses. Nonetheless, several limitations should be considered. First, the cross-sectional data do not distinguish enduring vulnerability from changes associated with the current depressive episode, illness progression, or treatment. Longitudinal studies will be needed to examine the stability and evolution of individual deviation profiles. Second, regional and network measures were obtained by aggregating extreme connections. Because patients also showed a greater overall deviation burden, part of the observed overlap at broader scales may follow from having more extreme connections. Analyses controlling for individual deviation burden are needed to establish whether particular systems are involved beyond this expectation. Third, the findings were derived using one cortical and subcortical parcellation scheme. Other spatial resolutions and parcellations should be examined, and residual effects of acquisition site and demographic differences, particularly education, cannot be fully excluded. Fourth, the present analyses did not test associations between multiscale deviations and specific symptoms or treatment outcomes. Richer clinical phenotyping and independent samples will be important for evaluating their clinical relevance and generalizability. Finally, our analyses were restricted to resting-state FC. Complementary structural, molecular, and genetic data may help clarify the biological basis of the observed spatial patterns.

## Conclusion

The functional connections showing extreme deviations in MDD were highly individualized, but the regions and networks involved were more consistently shared across patients. The patterns also differed for positive and negative deviations. Considering these spatial scales together helps relate individual connectome variation to the brain systems repeatedly implicated in depression, while leaving its clinical significance to be established in future work.

## DATA AVAILABILITY

The data analyzed in this study were obtained from the DIRECT Phase II dataset released by the Depression Imaging REsearch ConsorTium (DIRECT), available at the Psychological Science Data Bank (Science Data Bank) under DOI: 10.57760/sciencedb.psych.00689 (https://doi.org/10.57760/sciencedb.psych.00689). The dataset has been under unrestricted sharing since January 1, 2026. Access requires signing a Data Use Agreement and submitting the signed copy to. All data produced in the present study are available upon reasonable request to the authors.

https://rfmri.org/DIRECTPhase2

## CODE AVAILABILITY

Analysis scripts were adapted from the publicly available repository https://github.com/ivaili/MultiscaleHeterogeneity, with modifications implemented to accommodate the present dataset and analyses.

## ACKNOWLEDGEMENTS

This work was supported by the National Natural Science Foundation of China (Grant Nos. 32671445, 32300861 and 82202247) and the Natural Science Foundation of Chongqing (CSTB2023NSCQ MSX0896).

