## Supplemental Materials for "Scale-Dependent Convergence of Individualized Functional Connectivity Deviations in Major Depressive Disorder"

### Supplemental Methods

#### Mixture-Model Normalization of Functional Connectivity

To distinguish connectivity values close to the background distribution from stronger positive and negative connections, we applied a mixture-model normalization to each participant's functional connectivity (FC) matrix. After Fisher's r-to-z transformation, the distribution of FC estimates was described using three components. A Gaussian component centered near zero represented the central distribution, while two Gamma components modeled the positive and negative tails. This approach characterizes the tails of the FC distribution without treating all coefficients as equally informative.

Each FC estimate was then standardized relative to the Gaussian component using its estimated mean and standard deviation. Values near the center of this component remained close to zero, whereas connections farther into the positive or negative tails received larger standardized values. The procedure preserves continuous FC values rather than assigning connections to signal and noise using a hard cutoff. This normalization was based on previously described mixture-model approaches (1–3).

### Supplemental Results

#### Evaluation of Normative Model Performance

Normative model performance was assessed at each connection using four measures: prediction accuracy, mean standardized log loss (MSLL), and the skewness and kurtosis of pseudo-z scores (Figure S1). Prediction accuracy was defined as the Pearson correlation between observed and predicted FC values. Across connections, correlations were predominantly between $r = 0.1$ and $r = 0.2$. These values indicate modest edge-wise prediction accuracy, which should be considered when interpreting deviations from model expectations.

MSLL assessed the predictive distribution relative to a reference model. It compares the log loss of observed FC values under the normative model with that under a baseline prediction distribution. Lower values indicate better probabilistic prediction relative to the reference. Across most connections, MSLL values were close to zero. This indicates performance similar to the reference model for many connections and should not, by itself, be taken as evidence of strong individual-level prediction.

We also examined the skewness and kurtosis of the pseudo-z score distributions to assess their departure from a Gaussian reference. Pseudo-z scores were obtained by mapping empirical quantiles of the observations onto corresponding quantiles of a standard normal distribution. Skewness close to zero and kurtosis close to three indicate approximately symmetric, Gaussian-shaped distributions. Both statistics were generally close to these reference values (Figure S1). These diagnostics describe distributional properties of the normative model evaluation and are distinct from the extreme-deviation threshold used in the main analyses.

### Sensitivity Analyses

To examine the consistency of the main regional and network findings, we compared each sensitivity-derived MDD–HC spatial difference pattern with the corresponding primary pattern using Pearson correlation. The sensitivity analyses included sex-specific subsamples, first-episode and unmedicated patients, alternative thresholds for extreme FC deviations, and alternative regional degree-threshold ranges. Table S2 reports the correlations for positive and negative deviations separately. These correlations quantify spatial correspondence with the primary analysis and do not constitute an independent replication.

**Table S1. Site Distribution by Diagnostic Group**

| Site | MDD $n$ | MDD % | HC $n$ | HC % |
| --- | --- | --- | --- | --- |
| 1 | 278 | 17.6 | 244 | 18.7 |
| 2 | 137 | 8.7 | 63 | 4.8 |
| 3 | 20 | 1.3 | 20 | 1.5 |
| 4 | 31 | 2 | 29 | 2.2 |
| 5 | 127 | 8.1 | 57 | 4.4 |
| 6 | 57 | 3.6 | 98 | 7.5 |
| 7 | 21 | 1.3 | 30 | 2.3 |
| 8 | 43 | 2.7 | 41 | 3.1 |
| 9 | 47 | 3 | 25 | 1.9 |
| 10 | 81 | 5.1 | 68 | 5.2 |
| 11 | 113 | 7.2 | 68 | 5.2 |
| 12 | 62 | 3.9 | 32 | 2.5 |
| 13 | 31 | 2 | 28 | 2.1 |
| 14 | 135 | 8.6 | 145 | 11.1 |
| 15 | 33 | 2.1 | 35 | 2.7 |
| 16 | 83 | 5.3 | 81 | 6.2 |
| 17 | 37 | 2.3 | 49 | 3.8 |
| 18 | 33 | 2.1 | 31 | 2.4 |
| 19 | 32 | 2 | 32 | 2.5 |
| 20 | 20 | 1.3 | 20 | 1.5 |
| 21 | 62 | 3.9 | 55 | 4.2 |
| 22 | 35 | 2.2 | 24 | 1.8 |
| 23 | 59 | 3.7 | 28 | 2.1 |

**Table S2. Pearson Correlations of Sensitivity Analyses Results with the Original Analysis Result**

| | Regions | | Networks | |
| --- | --- | --- | --- | --- |
| | Positive deviations | Negative deviations | Positive deviations | Negative deviations |
| Only females | 0.87 | 0.87 | 0.93 | 0.90 |
| Only males | 0.71 | 0.79 | 0.84 | 0.82 |
| First episode | 0.90 | 0.92 | 0.95 | 0.95 |
| Unmedicated | 0.78 | 0.76 | 0.85 | 0.84 |
| $\lvert Z \rvert > 1.96$ | 0.83 | 0.85 | 0.94 | 0.91 |

| | Regions | | Networks | |
|---|---|---|---|---|
| $\|Z\| > 2.6$ | 0.87 | 0.85 | 0.93 | 0.92 |
| threshold ranges ($\tau$ = 1–10) for regional level analyses | 0.98 | 0.98 | - | - |
| threshold ranges ($\tau$ = 1–20) for regional level analyses | 0.99 | 0.99 | - | - |

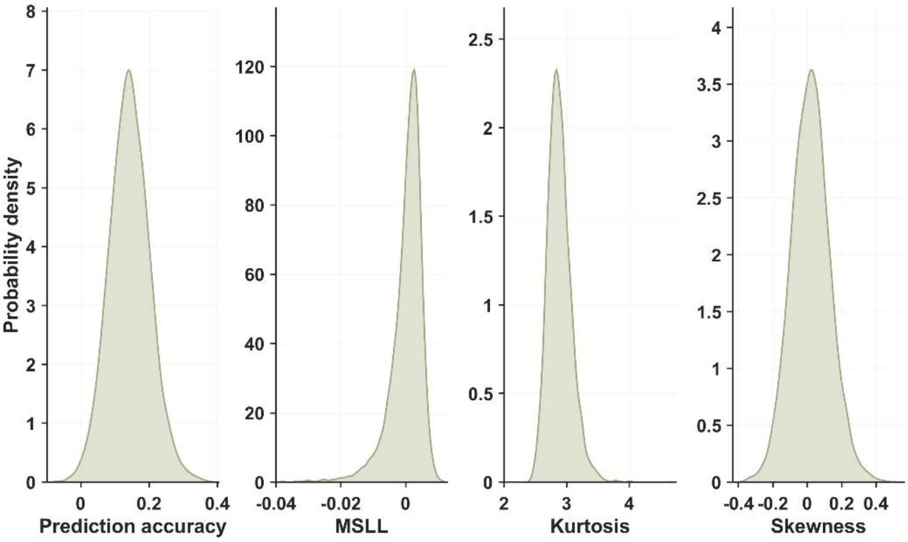


**Figure S1. Evaluation of normative model performance in healthy controls.** Distributions of four edge-wise metrics obtained from tenfold cross-validation in healthy controls. Prediction accuracy was measured by the Pearson correlation between observed and predicted FC values. MSLL compared predictive log loss with a reference model. Skewness and kurtosis summarize the pseudo-z score distributions, for which reference values are zero and three, respectively.
